# Characteristics, clinical presentation, and early outcomes of adults hospitalized with advanced HIV disease in Zambia

**DOI:** 10.64898/2026.12.12.26370247

**Authors:** Thandiwe Ngoma, Anushka Reddy Marri, Mariet Benade, Nancy Scott, Allison Morgan, Mike Mwale, Justin Silupumbwe, Suilanji Sivile, Prudence Haimbe, Hilda Shakwelele, Sydney Rosen

## Abstract

**Introduction:** Adults hospitalized with advanced HIV disease (AHD) are at high risk of death, yet relatively little is known about who they are, what care they receive, or what happens after discharge. We describe patients hospitalized with AHD within six months of starting or restarting antiretroviral therapy (ART) in Zambia, compare them with outpatients with AHD, and estimate linkage to outpatient care after hospital discharge.

**Methods:** We conducted a prospective observational study at eight hospitals in four Zambian provinces between May and September 2025. Adults admitted for AHD-related inpatient care who were initiating or re-initiating ART within the previous six months completed a structured survey. Responses were supplemented with hospital record data and linked to Zambia’s national electronic medical record system (SmartCare) to assess outpatient care at 30, 90 and 180 days after discharge. Deaths were identified from hospital records. We also compared inpatients with outpatients with AHD enrolled in primary clinics at the same facilities.

**Results:** We enrolled 87 inpatients (median age 39 years; 48% female) and 202 outpatients with AHD Inpatients were more likely than outpatients to report previous ART exposure (31% vs 15%). Among inpatients, baseline CD4 was documented for 56%, with a median (IQR) result of 157 (67,312) cells/mm^3^. Among 50 patients with discharge records, 31 (62%) had no documented follow-up plan and 12 (24%) had no ART prescription documented. Of the 87 inpatients enrolled in the study, 62 (71%) were matched to SmartCare. Evidence of outpatient HIV care after discharge was found for 26% by 30 days, 43% by 90 days, and 47% by 180 days. Eight participants (9%) were known to have died, six during admission and two in the 6 months after; post-discharge deaths are likely under-reported.

**Conclusions:** Hospital care for inpatients with HIV in Zambia has a number of gaps in service delivery, documentation of results, and post-discharge follow up, resulting in fewer than half of discharged patients with documented enrolment in outpatient care within six months. Relatively simple interventions have the potential to improve inpatient outcomes at low cost.

## Introduction

Advanced HIV disease (AHD), defined as a CD4 cell count below 200 cells/mm³ or WHO clinical stage 3 or 4 disease (1) among adults initiating or re-initiating antiretroviral therapy (ART), remains a major contributor to morbidity and mortality globally(2). Individuals with AHD are at high risk of opportunistic infections, hospitalization, disengagement from care, and death (3–6). Most people who develop AHD do so while off treatment, either before initiating ART for the first time or, increasingly, during a period of disengagement from care (1,7). The months immediately after starting or re-starting ART, before treatment has restored immune function and stable patterns of adherence have been established, represent a period of heightened vulnerability to advanced disease (8).

In Zambia, the Ministry of Health estimates that approximately 20% of people presenting for ART initiation or re-initiation have AHD (9). Some of these individuals are admitted for inpatient care, but relatively little is known about such patients. A study of AHD at a tertiary academic hospital in the capital, Lusaka, has reported AHD outcomes in that setting (10), but most patients are treated at first level facilities, and limited evidence is available about their characteristics or outcomes. Without this information, effective policies and interventions for preventing and managing AHD at hospital level and improving post-discharge outcomes cannot be designed.

To help fill this gap in the evidence base, we surveyed adults hospitalized for AHD within six months of ART initiation or re-initiation and linked survey responses to hospital charts and outpatient ART electronic medical record (EMR) data. In this paper, we characterize hospitalized patients with AHD, compare them to outpatients with AHD, describe the characteristics of their admission, and assess early post-discharge outcomes.

## Methods

### Study sites

The study was conducted in 24 facilities in Lusaka, Central, Copperbelt, and Southern provinces (11). Eight (five rural, three urban) have inpatient wards, as well as outpatient ART clinics. Patients are admitted to inpatient care through referral from the site’s own ART clinic, referral from a lower-level health facility that does not offer inpatient care, or direct presentation to the hospital.

### Study population and recruitment

Eligible study participants were adults living with HIV admitted for AHD-related inpatient care who had initiated or re-initiated ART within the previous six months. AHD was defined as a CD4 count below 200 cells/mm³ and/or WHO clinical stage 3 or 4 disease or, where laboratory or staging results were not available at the time of enrollment, clinical assessment by the treating team that the admission was AHD-related. Research assistants consulted hospital clinical staff and reviewed admission logs to identify potentially eligible participants. Individuals who were pregnant or receiving antenatal care, unable to provide informed consent, confined to tuberculosis isolation wards or intensive care units, or otherwise considered by the attending clinical team to be too unwell to participate, were excluded. Eligible individuals who provided written informed consent for survey participation and review of medical records were enrolled during their stay or on the day of discharge.

### Data collection

Research assistants administered a structured survey covering demographic, socioeconomic, clinical, and HIV care characteristics, including referral pathways, prior healthcare utilization, and experiences during admission. Surveys were conducted in a private setting, and participants were compensated 130 ZMW (approximately $5.00 USD) for their time. Study identification numbers were used in place of personal identifiers for all analysis.

Survey responses were supplemented with data abstracted from hospital medical records (admission and discharge dates, diagnoses, laboratory investigations, treatments, follow-up plans, and other clinical information documented during the admission) where available and entered on the same tablets. Using admission registers, we also created a census of all patients enrolled for HIV at 7 of the 8 study sites during the study enrollment period to determine the proportion of all potentially eligible patients who were ultimately enrolled in the study (census data could not be obtained for the 8^th^ site).

Post-discharge outcomes were assessed with data from Zambia’s national EMR system, SmartCare (12) for the period from 12 months before study enrollment through June 2026. Participants were matched to SmartCare records from study facilities using their record numbers, dates of birth, and other identifying fields. Because SmartCare records are created when ART is started at outpatient clinics and inpatient data are not routinely captured, inpatients not previously on ART may not appear in SmartCare at discharge, and no system links hospital in-patient records to SmartCare or other primary clinic systems.

### Post-discharge outcomes

Patient outcomes assessed were cumulative linkage to outpatient care at a primary health care facility and mortality at 30, 90, and 180 days after hospital discharge. Participants were considered linked to care if SmartCare documented a clinic visit or laboratory test within the time window. Linkage was cumulative, so participants linked by day 30 were also counted as linked at days 90 and 180. Linkage to care and mortality were assessed within an observation period from 5 May 2025 to 26 June 2026, giving every participant more than 180 days of potential follow-up. Deaths were identified from hospital records, including the discharge outcome recorded in the chart and notes made by data collectors during record review. Post-discharge deaths not recorded in hospital records could not be ascertained.

### Sample size and data analysis

AHD-Zambia was an exploratory, observational study with no pre-defined target sample size or power calculation. Our sample size was instead dictated by study resources, the five-month enrollment period available, and the number of hospital admissions meeting study criteria during this period.

Baseline demographic, socioeconomic, clinical, HIV treatment, and hospitalization characteristics were summarized using descriptive statistics. Categorical variables were reported as frequencies and percentages and continuous variables as medians and interquartile ranges. We compared the age, sex, and prior treatment and hospitalization history of participants matched and not matched to SmartCare to assess whether the matched subset differed from the full cohort. Linkage to care is reported cumulatively among clients matched to SmartCare records (“matched participants”) and as a proportion of all participants. Clients who could not be matched to SmartCare records (“unmatched participants”) were counted as not linked to care.

### Comparison cohort

To contextualize results of this study, we compared our hospitalized cohort with participants in the outpatient arm of the AHD-Zambia study (11), restricted to the same eight healthcare facilities (n=202). These participants were screened at outpatient clinics at the point of ART initiation or re-initiation, were within their first six months on ART, and were classified as having AHD only if a CD4 count below 200 cells/mm³ and/or WHO stage 3 or 4 was documented; hospitalized participants could be classified by the treating team’s clinical assessment alone. They completed the same survey as the hospitalized cohort.

### Ethics

The AHD-Zambia study was approved by the Boston University Medical Campus Institutional Review Board (H-45653), the ERES Converge Institutional Review Board in Zambia (2025-Feb-037), and the Zambian National Health Research Authority (NHRA-1973/21/02/2025). All participants provided written informed consent. The study is registered as Clinicaltrials.gov NCT06904456.

## Results

### Study sample

We enrolled 87 patients between 5 May and 30 September 2025 (Figure 1). All but one of these patients were admitted to the 7 hospitals for which we had admission census data; the 86 participants enrolled from these sites comprised 27% of all potentially eligible inpatients at these 7 hospitals during the study enrollment period. SmartCare data were accessed for research purposes on 27 June 2026.

**Figure 1.**
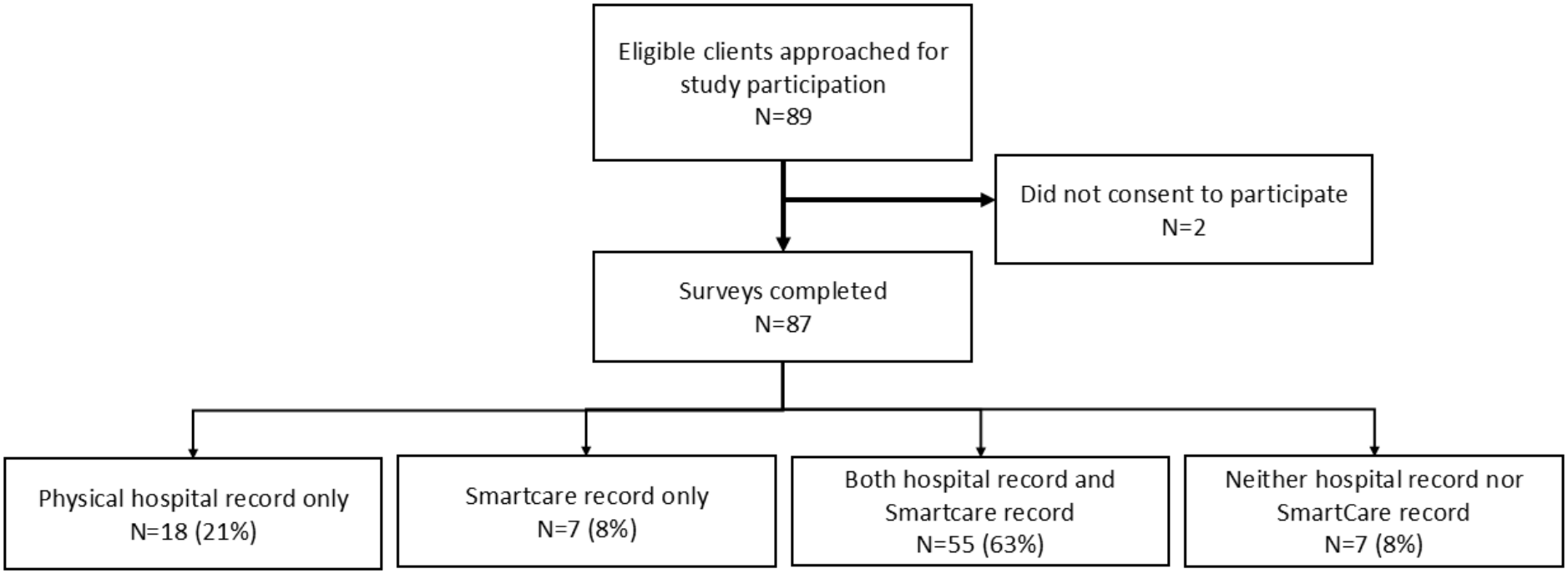
Flow of participants through enrollment and linkage to hospital and electronic medical records, May-September 2025

### Participant characteristics

Characteristics of the inpatient cohort and the outpatient comparison cohort are shown in Table 1. The two groups were similar in age and sex. Inpatients were more socioeconomically disadvantaged: they were more likely to be unable to read, to be employed in farming, and to lack electricity and piped water at home, though food insecurity was similar between groups. We note that a larger proportion of inpatients were enrolled from facilities in rural areas (68% v 43%), which may account for some of the differences shown in Table 1. When we compared inpatients and outpatients in rural and urban facilities separately, differences were smaller or no longer present (Supplementary Table 1).

**Table 1.** Characteristics of inpatients and outpatients with AHD.

| **Characteristic<br>N (%) or median (IQR)** | **Inpatients<br>N=87** | **Outpatients with AHD (comparison cohort) N=202** |
|---|---|---|
| Sex (female) | 42 (48%) | 93 (46%) |
| Age (years) | 39 (32, 46) | 36 (30, 44) |
| Setting of facility at which sought care |  |  |
| Urban | 28 (32%) | 116 (57%) |
| Rural | 59 (68%) | 86 (43%) |
| Highest education completed |  |  |
| No schooling | 13 (15%) | 8 (4%) |
| Primary | 43 (49%) | 101 (50%) |
| Secondary or higher | 31 (36%) | 93 (46%) |
| Reading level |  |  |
| Read well | 26 (30%) | 104 (51%) |
| Read somewhat | 29 (33%) | 54 (27%) |
| Cannot read | 32 (37%) | 44 (22%) |
| Comfortable/somewhat comfortable speaking English | 52 (60%) | 144 (71%) |
| Primary occupation |  |  |
| Formal employment | 12 (14%) | 36 (18%) |
| Informal employment | 19 (22%) | 75 (37%) |
| Farming | 27 (31%) | 32 (16%) |
| Unpaid work/retired/unemployed | 29 (33%) | 59 (29%) |
| Housing |  |  |
| Electricity in home | 37 (43%) | 124 (61%) |
| Access to piped water | 51 (59%) | 156 (77%) |
| Food insecurity |  |  |
| Never went without food in past month | 48 (55%) | 113 (56%) |
| Seldom went without food in past month | 13 (15%) | 19 (9%) |
| Sometimes went without food in past month | 23 (26%) | 63 (31%) |
| Often went without food in past month | 3 (4%) | 7 (3%) |
| Difficulty finding ZMW 100 (approximately \$4) for treatment or medicines if someone in household became ill |  |  |
| Very difficult/difficult | 61 (70%) | 145 (72%) |
| Very easy/easy | 26 (30%) | 57 (28%) |
| Access to care |  |  |
| Travel time to access care (round-trip), hours | 2.3 (2.0, 3.2) | 2.7 (2.0, 4.0) |
| Transport cost per visit, Zambian Kwacha | 100 (50, 100) | 40 (10, 100) |
| Transport cost per visit, 2025 US Dollars* | \$3.95 (1.98, 3.95) | \$1.58 (0.40, 3.95) |
| ART status at time of study enrollment |  |  |
| Not initiated ART yet (enrolled in study while awaiting ART initiation) | 7 (8%) | 7 (3%) |
| Started or restarted ART today | 48 (55%) | 115 (57%) |
| Started or restarted ART 0-1 month ago | 27 (31%) | 40 (20%) |
| Started or restarted ART >1 month ago | 5 (6%) | 40 (20%) |
| How participant feels physically today |  |  |
| I feel very sick | 13 (15%) | 15 (7%) |
| I feel a little sick | 63 (72%) | 104 (51%) |
| I feel fine/not sick at all | 11 (13%) | 83 (41%) |
| Reported symptoms on day of study enrollment among those who reported feeling a little or very sick (multiple responses allowed) | n=76 | n=119 |
| Fatigue | 49 (64%) | 58 (49%) |
| Headache | 42 (55%) | 43 (36%) |
| Cough | 32 (42%) | 57 (48%) |
| Fever | 27 (36%) | 34 (29%) |
| Night sweats | 20 (26%) | 26 (22%) |
| Diarrhoea | 16 (21%) | 18 (15%) |
| Trouble breathing/ respiratory infection | 12 (16%) | 24 (20%) |
| General malaise | 11 (14%) | 12 (10%) |
| Other symptoms | 17 (22%) | 29 (24%) |
| None | 4 (5%) | 10 (8%) |
| Duration of symptoms (days) | 7 (5, 14) | 7 (4, 21) |

Percentages may not sum to 100% due to rounding
\*Average 2025 exchange rate of 25.28 ZMW per \$1 USD.

Very similar proportions of inpatients and outpatients (55% and 57%) initiated ART on the day of study enrollment (during or at the end of their hospital admission), had initiated within the previous six months (37% and 40%), and were not yet on ART (8% and 3%). Not surprisingly, more inpatients said that they felt very or a little sick at enrollment (87% vs. 59%).

### HIV testing, treatment, and care history

Baseline CD4 was documented for 49 inpatients (56%) and 167 outpatients (83%) (Table 2). The higher median among inpatients (157 vs 104 cells/mm³) and lower proportion with CD4 counts <200 cells/mm^3^ (31% of inpatients and 70% of outpatients) likely reflects a difference in how AHD was determined in the two groups. Outpatients were classified as having AHD only if they had a CD4 count below 200 or WHO stage 3 or 4, and 84% of those with a value reported (141/167) were below 200. Inpatients could be classified without a CD4 count, and only 55% of those with a value reported (27/49) were below 200.

**Table 2.** Clinical characteristics and HIV care history among hospitalized AHD patients and outpatients with AHD.

| **Characteristic<br>N (%) or median (IQR)** | **Inpatients** | **Outpatients with AHD (comparison cohort)** |
|---|---|---|
| ***Among all participants enrolled in study*** | N=87 | N=202 |
| Baseline CD4 counts* |  |  |
| Baseline CD4 count documented, n | 49 (56%) | 167 (83%) |
| Median (IQR) baseline CD4 count among those documented | 157 (67,312) | 104 (48,190) |
| CD4 count strata |  |  |
| 0-49 cells/mm3 | 8 (9%) | 46 (23%) |
| 50-199 cells/mm3 | 19 (22%) | 95 (47%) |
| ≥200 cells/mm3 | 22 (25%) | 26 (13%) |
| No documented baseline CD4 | 38 (44%) | 35 (17%) |
| WHO staging |  |  |
| Stage documented, n | 64 (74%) | 165 (82%) |
| WHO stage 3 or 4 among those documented, n (%) | 50 (78%) | 127 (77%) |
| Timing of first positive HIV test |  |  |
| Today | 23 (26%) | 61 (30%) |
| Within past month | 27 (31%) | 66 (33%) |
| Within past year | 14 (16%) | 49 (24%) |
| More than one year ago | 20 (23%) | 24 (12%) |
| Don’t know/Can’t remember | 3 (3%) | 2 (1%) |
| Basis for AHD diagnosis |  |  |
| CD4 count only | 4 (5%) | 75 (37%) |
| WHO stage only | 27 (31%) | 61 (30%) |
| Both CD4 count and WHO stage | 23 (26%) | 66 (33%) |
| Clinical judgment; no documented value meeting AHD criteria† | 33 (38%) | 0 (0%) |
| Has disclosed HIV status to another person | 70 (80%) | 149 (74%) |
| HIV medication taken on study enrollment day |  |  |
| Took medication | 41 (47%) | n.a. |
| Did not take medication but was on ART | 14 (16%) | n.a. |
| Did not take medication and was not on ART | 32 (37%) | n.a. |
| Previous ART experience (self-report) |  |  |
| Tested positive for first time today, prior ART experience not applicable | 23 (26%) | 61 (30%) |
| Tested positive before today, no prior ART experience | 36 (41%) | 108 (53%) |
| Don’t know/Unsure of ART experience | 1 (1%) | 3 (1%) |
| Previously stopped ART | 27 (31%) | 30 (15%) |
| Number of prior ART interruptions, median (IQR) | 1 (1,3) | 1 (1,2) |
| ***Among those with self-reported ART interruption (multiple responses allowed)*** | n=27 | n=30 |
| Reasons for stopping ART |  |  |
| Felt healthy/no longer needed treatment | 7 (26%) | 8 (27%) |
| Side effects | 3 (11%) | 2 (7%) |
| Stigma/disclosure concerns | 3 (11%) | 5 (17%) |
| Structural barriers (transport, cost, time) | 13 (48%) | 11 (37%) |
| Ran out of medication | 11 (41%) | 10 (33%) |
| Relocated | 5 (19%) | 15 (50%) |
| Other | 4 (15%) | 7 (23%) |
| Reasons for returning to care |  |  |
| Ill health | 21 (78%) | 24 (80%) |
| Encouraged by family/friends | 13 (48%) | 12 (40%) |
| Traced by health facility | 5 (19%) | 6 (20%) |
| Always intended to return | 5 (19%) | 9 (30%) |
| Other | 6 (22%) | 2 (7%) |

<sup>†</sup>Includes 18 inpatients with no CD4 or WHO stage documented and 15 with values documented that did not meet AHD criteria. Hospitalized participants were enrolled in the study on the basis of an AHD diagnosis by the treating team, regardless of CD4 count or WHO stage; outpatients were classified as having AHD only where a qualifying CD4 and/or WHO stage was documented. \*Reports baseline CD4 status using the best available value from any source (hospital chart or SmartCare).

More than a quarter of both inpatients (26%) and outpatients (30%) self-reported that they had first tested HIV-positive on the day of study enrollment; inpatients in this category were thus first diagnosed with HIV after hospital admission. Inpatients were more likely than outpatients to report a previous ART interruption (31% vs. 15%), a difference that persisted in analyses stratified by rural and urban facilities (Supplementary Table 1). Among those who reported a previous interruption, inpatients most often cited structural barriers (48%) and running out of medication (41%), whereas outpatients most often cited relocation (50%) as the main reason for the interruption. Ill health was the most common reason for returning to care in both groups (78% and 80%).

### Self-reported hospitalization experiences

Only a quarter of inpatients (24%) believed they were hospitalized because of HIV or AHD (Table 3). Just over half (52%) recalled being told they had AHD during the current admission. Few reported a previous AHD diagnosis (13%) or a previous HIV-related hospitalization (15%). Despite being hospitalized for AHD-related care, 68% showed little or no understanding of AHD. Most (72%) reported coming initially to the study facility (either via the ART clinic or directly to the hospital) rather than being referred from another facility.

**Table 3.** Inpatient knowledge, experiences, and hospitalization history among hospitalized AHD participants (N=87)

| **Characteristic (N=87 unless otherwise specified)** | **N (%) or median (IQR)** |
|---|---|
| ***Knowledge of AHD*** |  |
| Patient recalled being told they had AHD |  |
| Yes | 45 (52%) |
| No/don’t know | 42 (48%) |
| When was the patient told they have AHD? (N=45) |  |
| Today/within the past week | 40 (89%) |
| Within the past month | 3 (7%) |
| More than a month ago | 2 (4%) |
| Knowledge of advanced HIV disease |  |
| No knowledge/unclear | 59 (68%) |
| General illness/severity-based definition | 6 (7%) |
| Clinical concepts (CD4, immunity, viral load) | 19 (22%) |
| Opportunistic infections | 3 (3%) |
| Reason participant believed they were hospitalized (self-reported) |  |
| HIV/AHD/immunological illness | 21 (24%) |
| **Characteristic (N=87 unless otherwise specified)** | **N (%) or median (IQR)** |
| General illness/weakness | 17 (20%) |
| Gastrointestinal illness | 12 (14%) |
| Non-communicable disease | 10 (11%) |
| Respiratory illness | 6 (7%) |
| Injury/trauma | 6 (7%) |
| Infectious diseases | 5 (6%) |
| Neurological/acute severe illness | 3 (3%) |
| Treatment interruption/non-adherence | 3 (3%) |
| Other | 4 (5%) |
| ***Diagnosis and referral for admission*** |  |
| Referral to current hospital |  |
| Referred from another facility | 23 (26%) |
| Came initially to this facility (ART clinic or directly to hospital) | 63 (72%) |
| Don’t know | 1 (1%) |
| Time from external referral to hospital admission (N=23 referred from another facility) |  |
| 1 day | 8 (35%) |
| 2-7 days | 13 (57%) |
| > 7 days | 2 (9%) |
| Diagnosis of AHD before current admission |  |
| Yes | 11 (13%) |
| No | 67 (77%) |
| Don't know/can't remember | 9 (10%) |
| Time since AHD diagnosis (N=11 diagnosed before current admission) |  |
| <1 month | 4 (36%) |
| 1-3 months | 3 (27%) |
| 4-6 months | 1 (9%) |
| > 6 months ago | 3 (27%) |
| Received counselling during admission | 61 (70%) |
| Topics discussed (among the 61 counselled; multiple responses allowed) |  |
| Importance of adherence | 60 (98%) |
| Stigma/psychosocial support | 41 (67%) |
| Maintaining good health | 34 (56%) |
| Nutrition and lifestyle counselling | 33 (54%) |
| HIV disclosure support | 29 (48%) |
| Preventing transmission/risk reduction | 21 (34%) |
| What to do if appointment is missed | 17 (28%) |
| Overcoming barriers to care | 9 (15%) |
| U=U* | 8 (13%) |
| ***Previous admissions for HIV or AHD*** |  |
| Previous hospitalization for HIV/AHD |  |
| Yes | 13 (15%) |
| No | 71 (82%) |
| Don't know/can't remember | 3 (3%) |
| Time since previous HIV/AHD hospitalization (N=13 previously hospitalized) |  |
| <1 month | 2 (15%) |
| 1-6 months | 2 (15%) |
| 6 months-1 year | 2 (15%) |
| 1-5 years ago | 5 (39%) |
| > 5 years ago | 2 (15%) |
| Reason for previous HIV/AHD hospitalization (N=13 previously hospitalized) |  |
| Very sick/general sickness | 6 (46%) |
| **Characteristic (N=87 unless otherwise specified)** | **N (%) or median (IQR)** |
| Meningitis/TB/other opportunistic infection | 3 (23%) |
| Low CD4/high viral load | 2 (15%) |
| High blood pressure | 2 (15%) |
| ***Future HIV treatment*** |  |
| ART supply received at discharge (n=25 interviewed on day of discharge, rather than during admission) |  |
| None | 4 (16%) |
| 2 weeks | 2 (8%) |
| 1 month | 15 (60%) |
| No data | 4 (16%) |
| Planned location for follow-up HIV care |  |
| This facility | 66 (76%) |
| Another facility | 16 (18%) |
| Other | 5 (6%) |

\*U=U (Undetectable = Untransmittable) is the evidence-based message that people living with HIV who take ART as prescribed and maintain an undetectable viral load do not transmit HIV to their sexual partners (13).

Seventy percent of participants (61/87) reported receiving counselling during admission. Among those counselled, discussions most often covered adherence (98%), stigma and psychosocial support (67%), and maintaining health (56%); fewer discussed missed appointments (28%), barriers to care (15%), or U=U (13%).

Of the 25 participants interviewed on the day of discharge, 15 (60%) left with a one-month supply of ART, 2 (8%) with a two-week supply, and 4 (16%) with none; data were missing for 4 (16%). Most participants (76%) planned to receive follow-up HIV care at the same facility’s outpatient clinic.

### Admission and discharge characteristics from record review and survey

Physical hospital records were available for review for 73 of 87 participants in the study (84%) (Figure 1, Table 4). The denominator for the results in this section is 73 unless otherwise specified.

**Table 4.** Clinical characteristics and hospitalization findings from hospital records (N=73)

| **Characteristic** | **N (%) or median (IQR)** |
|---|---|
| Age (years) | 40 (33.8, 45.5) |
| Sex (female) | 36 (49%) |
| ***Characteristics at admission*** |  |
| Primary admission diagnosis |  |
| Pulmonary TB | 15 (21%) |
| Severe anaemia | 9 (12%) |
| Cryptococcal meningitis | 5 (7%) |
| Pneumonia | 5 (7%) |
| **Characteristic** | **N (%) or median (IQR)** |
| Acute gastroenteritis | 4 (5%) |
| Malaria | 1 (1%) |
| Chronic diarrhoea | 1 (1%) |
| Sepsis | 1 (1%) |
| Other diagnoses<sup>\$</sup> | 32 (44%) |
| Tuberculosis diagnosed at or during admission<sup>§</sup> |  |
| Yes (includes those with a primary admission diagnosis of TB) | 38 (52%) |
| No | 20 (27%) |
| Don't know/No data | 15 (21%) |
| AHD diagnosis explicitly documented in file |  |
| Yes | 55 (75%) |
| No | 3 (4%) |
| Unknown/no data | 15 (21%) |
| ART regimen at admission |  |
| Not on ART currently | 36 (49%) |
| TDF/3TC/DTG** | 25 (34%) |
| TDF/FTC/EFV** | 2 (3%) |
| ABC/3TC/DTG** | 1 (1%) |
| Don't know/no data | 9 (12%) |
| ***Characteristics and services while admitted*** |  |
| Duration of stay, median (IQR), days | 5 (3-8) |
| CD4 counts conducted during admission* (n=73) |  |
| Tested, results available | 32 (44%) |
| Tested, no result | 27 (37%) |
| Not tested or no data | 14 (19%) |
| CD4 counts among available test results (n=32) |  |
| CD4 count, median (IQR) | 128 (66-293) |
| CD4 <50 cells/mm3 | 6 (19%) |
| CD4 50-99 cells/mm3 | 8 (25%) |
| CD4 100-199 cells/mm3 | 7 (22%) |
| CD4 ≥200 cells/mm3 | 11 (34%) |
| Viral load tests conducted during admission (n=73) |  |
| Tested, results available | 13 (18%) |
| Tested, no result | 27 (37%) |
| Not tested or no data | 33 (45%) |
| Viral load among available test results (n=13) |  |
| <50 copies/mL | 1 (7.5%) |
| 50–999 copies/mL | 1 (7.5%) |
| ≥1000 copies/mL | 11 (85%) |
| Received TB treatment during admission | 33 (45%) |
| ***Characteristics at discharge*** |  |
| Discharge destination (N=73) |  |
| Home | 50 (69%) |
| Lower-level facility | 7 (10%) |
| Died | 6 (8%) |
| Referred to higher-level facility | 4 (5%) |
| Unknown | 6 (8%) |
| ART prescribed at discharge (N=50) |  |
| 2 weeks | 7 (14%) |
| 1 month | 18 (36%) |
| ≥2 months | 6 (12%) |
| **Characteristic** | **N (%) or median (IQR)** |
| Already had ART supply | 2 (4%) |
| None prescribed | 12 (24%) |
| No data | 5 (10%) |
| Discharge ART regimen (N=31) |  |
| TDF/3TC/DTG** | 26 (84%) |
| Other regimen | 5 (16%) |
| Most common non-ART medications at discharge (N=50) |  |
| Co-trimoxazole | 23 (46%) |
| Paracetamol | 21 (42%) |
| Vitamin B complex | 20 (40%) |
| Iron/Ferrous sulphate | 18 (36%) |
| Pyridoxine | 14 (28%) |
| Isoniazid | 12 (24%) |
| Rifafour** | 10 (20%) |
| Fluconazole | 6 (12%) |
| Documented follow-up plan included in hospital chart (N=50) |  |
| Plan documented | 19 (38%) |
| ART clinic follow up | 15 (30%) |
| Phone follow up | 3 (6%) |
| Other follow-up plan | 1 (2%) |
| No plan documented | 21 (42%) |
| No data | 10 (20%) |

<sup>\$</sup>Other diagnoses included trauma and fractures, obstetric and gynaecological conditions, syphilis, viral hepatitis, herpes zoster, chronic kidney disease, and other acute medical presentations; a full list is provided in Supplementary Table 2.
<sup>§</sup>"Yes" includes TB recorded as the primary admission diagnosis, a secondary diagnosis, recorded in the chart’s TB diagnosis field. "No" reflects patients explicitly assessed and found not to have TB. See Supplementary Table 2 for the breakdown by source. \*CD4 testing conducted as part of routine care during the hospital stay, as documented in the hospital chart.
\*\*Abbreviations: TDF/3TC/DTG, tenofovir disoproxil fumarate/lamivudine/dolutegravir; TDF/FTC/EFV, tenofovir disoproxil fumarate/emtricitabine/efavirenz; ABC/3TC/DTG, abacavir/lamivudine/dolutegravir; Rifafour, fixed-dose combination of rifampicin, isoniazid, pyrazinamide and ethambutol.

An AHD diagnosis was explicitly documented by a clinician in the physical files for 55 of the 73 participants with hospital records (75%). Performance of a CD4 test was documented for 59/73 participants (81%), with a result available for 32 (44%); the median value was 128 cells/mm³ (IQR 66– 293), with 21 of the 32 (66%) below 200. A WHO stage was documented for 40/73 participants, of whom 37 (93%) were categorized in Stage 3 or 4 (Supplementary Table 2). Performance of a viral load test was documented for 40/73 participants (55%), with a result available for 13 (18%), of whom 11 (85%) had ≥1,000 copies/mL. TB was diagnosed and documented at or during admission in 38/73 participants (52%), of whom 33 (45%) received TB treatment. Median length of stay for the 73 participants with hospital records was 5 days (IQR 3-8).

Six of 73 participants (8%) died during hospitalization; 67 were discharged alive. Discharge records were located for 50 of the 67 discharged alive. Among these 50, 31 (62%) were prescribed ART at discharge and 12 (24%) were not; TDF/3TC/DTG was the most common regimen (26/31, 84%). A follow-up or referral plan was documented for 19 (38%). Screening for TB was recorded for 49 (67%) and for cryptococcal meningitis for 25 (34%) (Supplementary Table 2). Among the 50 with discharge records, co-trimoxazole was prescribed to 23 (46%) and isoniazid to 12 (24%) (Table 4).

### Post-discharge outcomes and linkage to care

We were able to match 62/87 participants (71%) to a SmartCare record, which was needed to ascertain post-discharge outcomes (Table 5). Matched participants were somewhat older and more often male than unmatched participants; prior ART interruption and previous HIV-related hospitalization were similar, while current ART use was more common among unmatched participants (84% vs. 55%). Matching was more common among those receiving care at the same hospital’s co-located ART clinic (83%) than elsewhere (43%) (Supplementary Table 3).

**Table 5.**
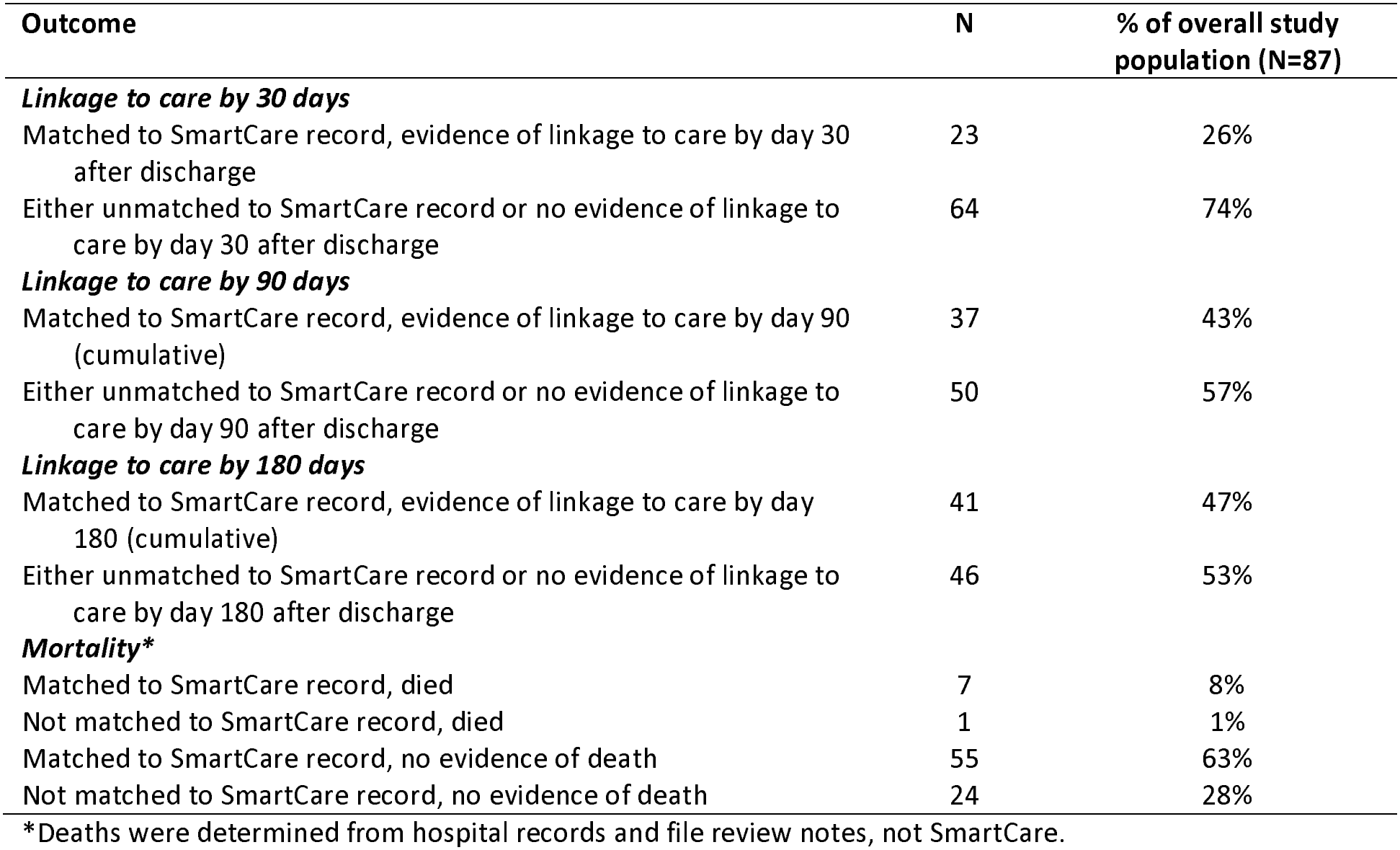
Linkage to care and mortality after discharge (N=87)

Overall, 23 of 87 participants (26%) had evidence of linkage to outpatient care by 30 days after discharge, 37 (43%) by 90 days, and 41 (47%) by 180 days (cumulative), with unmatched participants counted as not linked (Table 5). A total of 8/87 participants (9%) died during admission (n=6) or after discharge (n=2). Deaths after discharge could not be reliably ascertained and are likely undercounted. Among the 57 discharged alive and linked to SmartCare, 23 (40%) had evidence of linkage to care by 30 days after discharge, 37 (65%) by 90 days, and 41 (72%) by 180 days (cumulative); 16 (28%) had no record of receiving any outpatient care by day 180 (Table 5).

## Discussion

In this prospective study of adults hospitalized with AHD within six months of starting or restarting ART at eight Zambian hospitals, fewer than half (47%) had documented evidence of outpatient HIV care within 180 days of discharge. At least eight (9%) died. Both figures are likely underestimates due to incomplete data, but they point to important gaps in AHD management and monitoring for people at greatest risk of negative HIV-related outcomes.

Several factors likely contribute to the high proportion (53%) of participants with no evidence of outpatient care. Our SmartCare data extract covered only the study facilities, so any care participants received at other facilities would not appear in our data. Study participants who usually received HIV care at the study hospitals were more likely to be matched to their SmartCare records (83%) than those who usually received care elsewhere (43%). The 47% linkage estimate is therefore likely an underestimate of true uptake of post-discharge care. Hospitals cannot know what happened to the 53% without evidence of linkage, however, and their unknown outcomes warrant concern.

We identified eight deaths (9%) from hospital records alone, six during admission and two after discharge, but deaths among people who did not return to a study site hospital were missed and likely substantially undercounted. Published estimates of mortality after discharge are far higher than we observed: a meta-analysis reported pooled post-discharge mortality of 23% in studies from Africa (14), and about one in five adults discharged from the central referral hospital in Lusaka died within three months (10). Poor linkage to care appears central to post-discharge risk. In Tanzania, adults with HIV who attended an HIV clinic within one month of hospital discharge had markedly lower mortality than those who did not (15). Our 26% linkage by 30 days, though likely an underestimate, suggests that the transition from hospital to clinic is not adequately supported.

Our findings add to growing evidence that AHD in the current treatment era is not primarily a disease of the newly diagnosed. Three quarters of our cohort (74%) said they had tested positive for HIV before being admitted, 41% had tested positive before admission but reported no prior ART use, and 31% had previously stopped ART, twice the proportion among outpatients with AHD (15%). This is consistent with studies of hospitalized patients elsewhere. A global meta-analysis of admissions among people with HIV estimated that 60% were among people currently receiving ART (16). In Kenya and the Democratic Republic of Congo, 65% and 78% of patients had previously started ART (17), as had 92% of patients in a Zambian referral hospital chart review (18). Cyclical engagement in care is also very common in Zambia (19) Patients who are admitted to hospital after having disengaged from outpatient care, some more than once, thus comprise a large and growing proportion of those with AHD (20).

Our results suggest two low-cost, practical opportunities to improve outcomes. First, we noted that the services documented during admission fell short of the package of care recommended by the Zambia MOH for everyone with AHD (21). Elements of the package were documented frequently but not universally: screening for TB was recorded for 67% of patients and for cryptococcal disease for 34%. Among patients with discharge records, co-trimoxazole prophylaxis was prescribed to 46%, isoniazid preventive treatment to 24%, and ART to 62%. Less frequent was the documentation of results. Results were available for 54% of the CD4 tests and 33% of the viral load tests performed, rates very similar to those previously reported for a referral hospital in Lusaka (18). We cannot discern whether the missing results reflect tests that were never conducted (incomplete implementation of guidelines) or results that went unrecorded (incomplete documentation). Incomplete implementation of guidelines directly compromises quality of care; incomplete documentation of results hampers ascertainment of changes over time, precludes transferring inpatient data to outpatient providers, and distorts evaluation of inpatient care for program management. Encouraging and supporting consistent compliance with existing guidelines, e.g. through low-cost digital training and apps, may thus improve outcomes substantially.

A second opportunity to improve outcomes is to strengthen management of the discharge process. A quarter of patients with discharge records had no ART prescription documented, and only 38% had a discharge plan. Starting ART before discharge for patients not yet on treatment is important (14), yet it is not automatic: in Uganda, only half of patients newly diagnosed in hospital started ART before discharge, with inadequate preparation and advanced disease among the barriers (22). We suggest four ways to strengthen the discharge process.

1. First, every patient should leave with ART in hand, a scheduled appointment at a named clinic, and a printed set of instructions for next steps, in the patient’s preferred language. A visual “discharge roadmap” might also be helpful (23).
2. Second, a hospital employee, community health worker, or receiving clinic counselor should be assigned responsibility for confirming that an initial outpatient visit does take place (16). Zambian AHD guidelines mention discharge and linkage navigation services (21)but neither the hospital nor the receiving clinic is responsible for following up after discharge or ensuring post-discharge linkage to outpatient care. Clinics’ existing procedures and resources for tracing ART clients who miss scheduled visits could be used to track recently discharged patients as well (24).
3. Third, counselling before discharge should prepare patients for returning to care and what to expect at the receiving clinic. Hospital counselling almost always covered ART adherence but less often explained practical aspects of outpatient care and missed visits, and two thirds of inpatients could not say what AHD is. In other countries, some hospitalized patients with AHD reported that receiving only strict adherence messages and encountering negative responses to missed clinic visits discouraged treatment-taking and returning to care (25).
4. Fourth, inpatient records should routinely be transferred to SmartCare, so that outpatient providers can see admissions and hospitals can monitor outcomes. The simplest way to do this— whether to add an inpatient module to SmartCare and place a SmartCare terminal in each hospital ward for live use, assign a dedicated data clerk to manually enter hospital records into SmartCare, or adopt an electronic medical record system or intermediary platform for hospitals that synchronizes data with SmartCare—is a choice for the MOH to make.

Although it generated novel information about the status of Zambian inpatients with AHD, our study had several limitations. The sample was small, the analysis descriptive, and much of the history self-reported. Enrollment was limited to patients who were well enough to consent, so the most acutely ill and those who died early are likely under-represented. Finally, as discussed above, missing data were very common, our SmartCare extract of outpatient records covered only the study facilities, and deaths were known only if reported in hospital records. As a result, linkage is likely underestimated and mortality undercounted.

## Conclusions

Adults hospitalized with AHD continue to account for a large proportion of HIV-related morbidity and mortality. This study identified several gaps in AHD care at Zambian hospitals during admission and after discharge, and these gaps in turn pointed to practical ways to improve inpatient care and outcomes without investing substantial new resources. In an era in which global funding for HIV programs is falling, such simple solutions may offer the best near-term opportunity to address some of the shortcomings of existing services.

## Supplementary files

Supplementary Table 1. Inpatients and outpatients with AHD at the eight hub hospitals, overall and by hospital setting

Supplementary Table 2. Additional hospital record review findings (N=73)

Supplementary Table 3. Inpatients matched and not matched to a SmartCare record

## Artificial intelligence disclosure statement

We used Claude Sonnet 5.5 (Anthropic) while preparing this manuscript for proofreading and to correct syntax, grammar, and formatting. AI tools were not used to create, alter, or manipulate original research data and/or results or to generate text. The authors collected and analyzed all data and reviewed everything produced with AI assistance and take full responsibility for the accuracy, integrity, and final content of this publication.

## Conflict of interest

No competing interests were disclosed. SS holds a position in a government agency that has supervisory authority over the healthcare facilities involved in this study.

## Author contributions

All authors contributed to the conceptualization of the study. TN, NS, AJM, ARM, and SR developed the methodology. SR acquired study funding. ARM, JS, and MB analyzed the data. ARM, TN, NS, AJM, and SR drafted the manuscript. All authors reviewed and edited the manuscript.

## Data availability

Data generated by the study will be made publicly available in the Open Boston University repository (https://open.bu.edu/) after the study protocol has been closed (anticipated closure December 2027). Until then, data will remain under the supervision of the Boston University Medical Campus IRB, the ERES Converge Institutional Review Board, and the Zambian National Health Research Authority.

Requests can be sent to the BUMC IRB at. Data extracted from routine medical records (SmartCare) and from hospital records are owned by the study sites and the Zambia Ministry of Health and cannot be made publicly available by the authors. Researchers seeking access should request permission from the Zambia Ministry of Health at, specifying the indicators, facilities, time period, and intended use. Access is subject to Ministry approval.

## Funding

Funding for the study was provided by the Gates Foundation through INV-031690 to Boston University. The funder had no role in study design, data collection and analysis, decision to publish, or preparation of the manuscript.

---

**Supplementary Table 1.** Inpatients and outpatients with AHD at the eight hub hospitals, overall and by hospital setting.

| **Characteristic** | **All eight hospitals** |  | **5 Rural hospitals** |  | **3 Urban hospitals** |  |
|  | **Inpatients<br>(N = 87)** | **Outpatients<br>(N = 202)** | **Inpatients<br>(N = 59)** | **Outpatients<br>(N = 86)** | **Inpatients<br>(N = 28)** | **Outpatients<br>(N = 116)** |
|---|---|---|---|---|---|---|
| Age (years), median (IQR) | 39 (32, 46) | 36 (30, 44) | 40 (33, 46) | 34 (28, 42) | 34 (30.8, 44.5) | 37.5 (31.8, 44.3) |
| Male, n (%) | 45 (52%) | 109 (54%) | 30 (51%) | 42 (49%) | 15 (54%) | 67 (58%) |
| Farming as primary occupation, n (%) | 27 (31%) | 32 (16%) | 27 (46%) | 27 (31%) | 0 (0%) | 5 (4%) |
| First tested HIV-positive on the day of enrollment, n (%) | 23 (26%) | 61 (30%) | 21 (36%) | 32 (37%) | 2 (7%) | 29 (25%) |
| Previously took ART and stopped, n (%)† | 27 (43%) | 30 (22%) | 19 (51%) | 12 (23%) | 8 (31%) | 18 (21%) |
| Round-trip transport cost per visit (ZMW), median (IQR) | 100 (50, 100) | 40 (10, 100) | 100 (55, 145) | 80 (50, 107.5) | 30 (7.5, 70) | 20 (0, 50) |
| Round-trip travel time (minutes), median (IQR) | 140 (120, 195) | 160 (120, 240) | 140 (105, 210) | 150 (120, 180) | 145 (120, 172.5) | 180 (120, 270) |

Outpatients are participants classified as having AHD in the outpatient arm of the AHD-Zambia study, restricted to the same eight hospitals with inpatient capacity. Percentages are of participants with a response. † Among participants who did not test positive for the first time on the day of enrollment. This differs from the proportions in Table 2 (31% vs 15%), which use all participants as the denominator.

**Supplementary Table 2.** Additional hospital record review findings (N=73)

| **Characteristic** | **N (%)** |
|---|---|
| **Referral to hospital (from hospital chart)‡** |  |
| Yes | 13 (18%) |
| No | 49 (67%) |
| Don’t know/No data | 11 (15%) |
| **Tuberculosis diagnosed at or during admission, by source§** |  |
| TB recorded as primary admission diagnosis | 15 (21%) |
| TB recorded as secondary diagnosis only | 13 (18%) |
| TB recorded only in the chart’s TB diagnosis field | 10 (14%) |
| Any source (as in Table 4) | 38 (52%) |
| **Primary admission diagnoses coded as “Other” (n=32)⍰** |  |
| Other infections (syphilis, hepatitis B, herpes zoster) | 6 (8%) |
| Other medical (renal, metabolic, cardiovascular) | 6 (8%) |
| Trauma/wounds | 4 (5%) |
| Obstetric/gynaecological | 4 (5%) |
| Gastrointestinal | 4 (5%) |
| AHD/multiple conditions | 3 (4%) |
| No data | 5 (7%) |
| **Secondary admission diagnosis⍰** |  |
| Pulmonary TB | 13 (18%) |
| Pneumonia | 5 (7%) |
| Severe anaemia | 5 (7%) |
| Malaria | 3 (4%) |
| Oral/oesophageal candidiasis | 3 (4%) |
| Syphilis | 2 (3%) |
| **Characteristic** | **N (%)** |
| Gastroenteritis/diarrhoeal disease | 2 (3%) |
| Cryptococcal meningitis | 1 (1%) |
| Meningitis, unspecified | 1 (1%) |
| Urinary tract infection | 1 (1%) |
| Other | 13 (18%) |
| No secondary diagnosis | 28 (38%) |
| **Opportunistic infection screening during admission⍰** |  |
| Pulmonary TB | 49 (67%) |
| Cryptococcal meningitis | 25 (34%) |
| Oral candidiasis | 16 (22%) |
| Pneumonia | 11 (15%) |
| Severe bacterial infection | 10 (14%) |
| Cervical cancer | 8 (11%) |
| Extrapulmonary TB | 6 (8%) |
| Kaposi sarcoma | 5 (7%) |
| Herpes simplex | 4 (5%) |
| Other | 6 (8%) |
| No screening recorded/No data | 14 (19%) |
| **Opportunistic infection treatment during admission⍰** |  |
| Pulmonary TB | 33 (45%) |
| Pneumonia | 7 (10%) |
| Oral candidiasis | 7 (10%) |
| Cryptococcal meningitis | 6 (8%) |
| Severe bacterial infection | 3 (4%) |
| Cervical cancer | 1 (1%) |
| Kaposi sarcoma | 1 (1%) |
| Herpes simplex | 1 (1%) |
| Extrapulmonary TB | 0 (0%) |
| Other | 6 (8%) |
| No OI treatment recorded/No data | 22 (30%) |
| **WHO stage among those with a stage documented in the hospital chart (n=40)¶** |  |
| Stage 1 | 1 (3%) |
| Stage 2 | 2 (5%) |
| Stage 3 | 30 (75%) |
| Stage 4 | 7 (18%) |
| **Facility referred to for ART after discharge (n=50)** |  |
| Same facility | 44 (88%) |
| Another facility | 5 (10%) |
| Don’t know | 1 (2%) |
| **Discharge summary available (n=67 discharged alive)** |  |
| Yes | 50 (75%) |
| No | 17 (25%) |

⍰ Free-text primary diagnoses recorded as “Other,” grouped; full verbatim entries available on request. ⍰ Coded from free text; suspected (rule-out) diagnoses excluded; patients could have more than one. ⍰ Multiple responses allowed per patient. ‡ Table 3 reports referral by self-report (26% referred); the two sources differ. § Categories are mutually exclusive in the order shown (primary, then secondary, then TB diagnosis field only); “any source” is the number of unique patients. ¶ Table 2 reports WHO stage documented from all sources (n=64); this section is hospital chart only. Percentages use N=73 unless stated and may not sum to 100% due to rounding.

**Supplementary Table 3.** Inpatients matched and not matched to a SmartCare record.

| **Characteristic** | **Matched<br>(N = 62)** | **Not matched<br>(N = 25)** | **Proportion matched within each category** |
|---|---|---|---|
| Age (years), median (IQR) | 40 (32, 46) | 35 (31, 42) | – |
| Male, n (%) | 35 (56%) | 10 (40%) | – |
| Previously took ART and stopped, n (%) | 18 (29%) | 9 (36%) | – |
| Previous hospitalization for HIV or AHD, n (%) | 9 (15%) | 4 (16%) | – |
| Currently taking ART at the time of the survey, n (%) | 34 (55%) | 21 (84%) | – |
| **Usual HIV care site, n (%)** |  |  |  |
| This hospital | 48 (77%) | 10 (40%) | 83% (48/58) |
| Another facility | 10 (16%) | 13 (52%) | 43% (10/23) |
| Never received HIV care | 4 (6%) | 2 (8%) | 67% (4/6) |
| **Planned facility for follow-up HIV care, n (%)** |  |  |  |
| This facility | 53 (85%) | 13 (52%) | 80% (53/66) |
| Another facility | 8 (13%) | 8 (32%) | 50% (8/16) |
| Other or don't know | 1 (2%) | 4 (16%) | 20% (1/5) |
| **Hospital setting, n (%)** |  |  |  |
| Rural | 44 (71%) | 15 (60%) | 75% (44/59) |
| Urban | 18 (29%) | 10 (40%) | 64% (18/28) |

Participants are the 87 inpatients. Matching used record numbers, date of birth and other identifying fields. Percentages in the first two columns are column percentages; percentages for history variables use all participants in each group as the denominator. The last column shows the proportion of participants in each category who were matched.

